# Lung cancer attributable to tobacco and air pollution by sex in Pakistan’s provinces and South Asia, 1990–2023: a secondary analysis of the Global Burden of Disease Study 2023

**DOI:** 10.64898/2026.12.15.26370545

**Authors:** Muhammad Shahzaib, FNU Muhammad, Hrithika Jeswani, Muhammad Hamza Masood, Noman Yaseen, Tahira Bibi, Muhammad Zubair, Muhammad Zohaib Haider, Mohammad Yunas Suliman

## Abstract

**Background:** Tobacco smoking, household air pollution from solid fuels and ambient particulate matter all contribute to lung cancer in Pakistan, and exposure differs between men and women. We assessed lung cancer burden, trends and attributable risks by sex across Pakistan’s provinces and territories.

**Methods:** We analysed Global Burden of Disease 2023 estimates for Pakistan, its seven provinces and territories, four other South Asian countries, South Asia and the world, 1990– 2023. Trends were summarised as estimated annual percentage changes, the change in deaths was decomposed, and population attributable fractions were reported for five risk factors.

**Results:** In 2023, Pakistan had an estimated 11,134 (95% uncertainty interval 8,476–15,358) new cases and 10,862 (8,233–14,918) deaths, 178.2% more deaths than in 1990, 85.2% of the increase being due to population growth. The age-standardised mortality rate was 7.8 per 100,000, similar to South Asia (8.4) and about one-third of the global rate (22.2). It showed no overall trend (−0.01% per year; 95% CI −0.15 to 0.14) but fell in men (−0.67%) and rose in women (1.29%), in all seven provinces and territories; the male-to-female ratio was 1.10, compared with 2.38 in India. Smoking was the leading risk (41.3% of deaths, down from 57.6% in 1990), followed by household air pollution (19.3%) and ambient particulate matter (15.6%, up from 9.9%). In women, household air pollution (21.9%) exceeded smoking (15.2%). The ambient particulate matter share rose in every province and territory, most in Islamabad Capital Territory (12.0% to 28.4%).

**Conclusions:** Lung cancer mortality is rising among women in Pakistan, for whom household air pollution outweighs smoking, and the contribution of ambient particulate matter is growing. Tobacco control should be combined with clean household energy and air-quality policies targeted by province and sex.

## Introduction

Tracheal, bronchus and lung cancer (hereafter lung cancer) is the most commonly diagnosed cancer and the leading cause of cancer death worldwide, with an estimated 2.5 million new cases and 1.8 million deaths in 2022, accounting for about 12.4% of cancer diagnoses and 18.7% of cancer deaths [1]. Smoking is the major risk factor, but secondhand smoke, occupational carcinogens, ambient particulate matter pollution and household air pollution from solid fuels also contribute to the burden [2].

In 2013, the International Agency for Research on Cancer classified outdoor air pollution and particulate matter in outdoor air as carcinogenic to humans (Group 1), with lung cancer as the principal associated cancer [3]. Unlike smoking, air pollution affects whole populations, and in 2015 ambient fine particulate matter was the fifth-ranked risk factor for death worldwide [4]. Because smoking patterns, household fuel use and outdoor pollution differ, the relative contribution of each risk factor to lung cancer varies across populations [5]. Global Burden of Disease (GBD) analyses show that the age-standardised lung cancer burden attributable to ambient particulate matter has increased in Asia [6], whereas the burden from household air pollution has declined globally since 1990 [7]. GBD 2023 extends these estimates to 2023 with updated data and methods for 375 diseases and injuries and 88 risk factors in 204 countries and territories, including 660 subnational locations [8, 9]. National estimates may, however, hide considerable differences within countries, and few analyses have examined the subnational burden of lung cancer in South Asia or how the contributions of tobacco and air pollution differ between men and women.

Health outcomes differ across Pakistan’s provinces and territories [10], and the overall cancer burden in Pakistan has been described to 2019 [11]. To our knowledge, no study has evaluated the lung cancer burden attributable to tobacco and air pollution across Pakistan’s provinces and territories, or examined sex-specific differences with GBD 2023 estimates.

Exposure patterns in Pakistan are likely to differ by sex: in 2014, 22.2% of adult men but only 2.1% of adult women smoked tobacco [12], whereas biomass fuel remains widely used for cooking in rural Pakistan, and women, who do most of the cooking, are likely to receive the highest exposure to household air pollution [13]. National trends in age-standardised rates may therefore mask different trends in men and women, and increases in the number of deaths may reflect population growth, population ageing or changes in age-specific risk, which have different consequences for health planning.

This study used GBD 2023 estimates to assess the burden of lung cancer in Pakistan and its seven provinces and territories from 1990 to 2023 and to compare it with the other South Asian countries, the South Asia region and the world. We aimed to describe lung cancer incidence, deaths and disability-adjusted life years (DALYs) and their trends by location and sex; to decompose the change in cases and deaths into population growth, population ageing and epidemiological change; and to estimate and compare the burden attributable to smoking, secondhand smoke, household air pollution, ambient particulate matter and occupational carcinogens by sex.

## Materials and methods

### Study design and data source

This was a population-level secondary analysis of estimates from the GBD Study 2023, obtained from the GBD Results Tool of the Institute for Health Metrics and Evaluation [8, 14]. Estimates were extracted for 14 locations: the world, the GBD South Asia region, the five countries of the region (Bangladesh, Bhutan, India, Nepal and Pakistan) and Pakistan’s seven provinces and territories (Azad Jammu and Kashmir, Balochistan, Gilgit-Baltistan, Islamabad Capital Territory, Khyber Pakhtunkhwa, Punjab and Sindh), for males, females and both sexes. Reporting follows the Guidelines for Accurate and Transparent Health Estimates Reporting (GATHER) [15].

Ethics statement: this study used publicly available, aggregated and de-identified estimates from the Global Burden of Disease Study 2023 and did not involve human participants or individual-level data; ethics approval and consent to participate were therefore not required.

Three datasets were extracted. The core dataset contained lung cancer incidence, deaths and DALYs for each year from 1990 to 2023 as all-age counts, all-age rates and age-standardised rates. The age dataset contained age-specific counts and rates of incidence and deaths for both sexes in 1990 and 2023 in 20 age groups (<5 years, five-year groups from 5–9 to 90–94 years, and ≥95 years). The risk dataset contained deaths and DALYs attributable to each risk factor for each year from 1990 to 2023 by sex, as counts, percentages of the total burden and age-standardised rates.

### GBD framework and case definition

GBD classifies diseases and injuries in a four-level hierarchy [8]; tracheal, bronchus and lung cancer is a level 3 cause under neoplasms (level 2) and non-communicable diseases (level 1). It is defined mainly by ICD-10 codes C33–C34, and the same definition was applied to all locations, years, sexes and measures [16]. Deaths are estimated with the Cause of Death Ensemble model (CODEm) from vital registration, verbal autopsy and cancer registry data [9]; cancer incidence is derived from mortality estimates and modelled mortality-to-incidence ratios; years of life lost are calculated from deaths and standard life expectancy, years lived with disability from prevalence and disability weights, and DALYs as their sum [16]. Each estimate has a 95% uncertainty interval (UI), the 2.5th and 97.5th percentiles of 250 draws [8]. These are modelled estimates, not direct counts from a complete national surveillance system.

### Risk factor attribution

The burden attributable to risk factors was estimated with the GBD comparative risk assessment framework [5, 8]. The population attributable fraction (PAF) is the proportion of deaths or DALYs that would have been avoided if exposure had been at the theoretical minimum risk exposure level; it depends on the distribution of exposure in each population and the relative risk at each level of exposure. Five risk factors were analysed: smoking, secondhand smoke, household air pollution from solid fuels, ambient particulate matter pollution and occupational carcinogens. High fasting plasma glucose and a diet low in fruits are also GBD risk factors for lung cancer [2] but were not included. PAFs were reported for each location for 1990 and 2023 (both sexes) and by sex for 2023, together with attributable deaths in 2023 and the estimated annual percentage change (EAPC) in attributable age-standardised mortality rates. PAFs for different risks overlap and should not be summed, and they describe population-level attribution rather than individual causation.

### Statistical analysis

Incidence, deaths and DALYs were expressed as counts and as rates per 100,000. Age-standardised incidence (ASIR), mortality (ASMR) and DALY rates were calculated by GBD with the GBD world standard population [8]. Both-sex estimates were used for geographical comparisons and sex-specific estimates to compare men and women; sex differences were summarised as the male-to-female ratio of the ASMR in 2023. Percentage changes from 1990 to 2023 were calculated from point estimates, separately for counts and age-standardised rates. Differences between estimates were judged by the overlap of 95% UIs and interpreted cautiously when UIs overlapped.

Trends in age-standardised rates were summarised with the EAPC [17]: a linear regression of the natural logarithm of the rate on calendar year, ln(rate) = α + β × year + ε, was fitted and EAPC = 100 × (exp(β) − 1), with the 95% confidence interval (CI) derived from β. A trend was classified as increasing if the lower limit of the CI was above zero, decreasing if the upper limit was below zero and stable otherwise. The coefficient of determination (R²) was recorded, and models with R² below 0.5 were flagged as poorly described by a constant annual change. The CIs reflect regression uncertainty only and do not include GBD uncertainty.

The change in the number of incident cases and deaths between 1990 and 2023 in Pakistan was decomposed into population growth, population ageing and epidemiological change (change in age-specific rates) with the Das Gupta method [18]. The count in each year was expressed as the sum across the 20 age groups of total population × proportion of the population in the age group × age-specific rate, with the population in each age group derived from the age-specific counts and rates; the three components sum to the total change and are a statistical decomposition, not causal effects.

### Quality control, software and use of artificial intelligence

Before analysis, the core dataset was checked for complete years, duplicate rows, missing values and estimates outside their UIs, and age-specific counts were confirmed to sum to the all-age counts; no problems were found. Analyses and figures were produced in R version 4.6.1 (R Foundation for Statistical Computing, Vienna, Austria) with ggplot2, and all reported values were independently recomputed from the downloaded estimates. An artificial intelligence tool was used for language editing, grammar correction and clarity improvement; the authors verified all data and statements and take full responsibility for the content.

## Results

### Burden of lung cancer in 2023

In 2023, Pakistan had an estimated 11,134 (95% UI 8,476–15,358) new cases of lung cancer and 10,862 (8,233–14,918) deaths, accounting for 319,708 (240,856–444,687) DALYs (Table 1). The ASIR was 7.7 (5.8–10.7) and the ASMR 7.8 (5.8–10.7) per 100,000, similar to South Asia (8.4; 6.7–10.2) and India (8.0; 6.3–9.8) and about one-third of the global ASMR of 22.2 (20.2–24.1). Bangladesh had the highest ASMR in South Asia, at 12.8 (9.1–17.5). Among Pakistan’s provinces and territories, the ASMR was highest in Islamabad Capital Territory (12.6; 8.9–17.4) and Sindh (9.6; 7.0–12.7) and lowest in Balochistan (6.0; 4.3–8.7). Punjab had the most deaths, 5,687 (4,205–8,263), followed by Sindh with 2,978 (2,183–3,951).

**Table 1.**
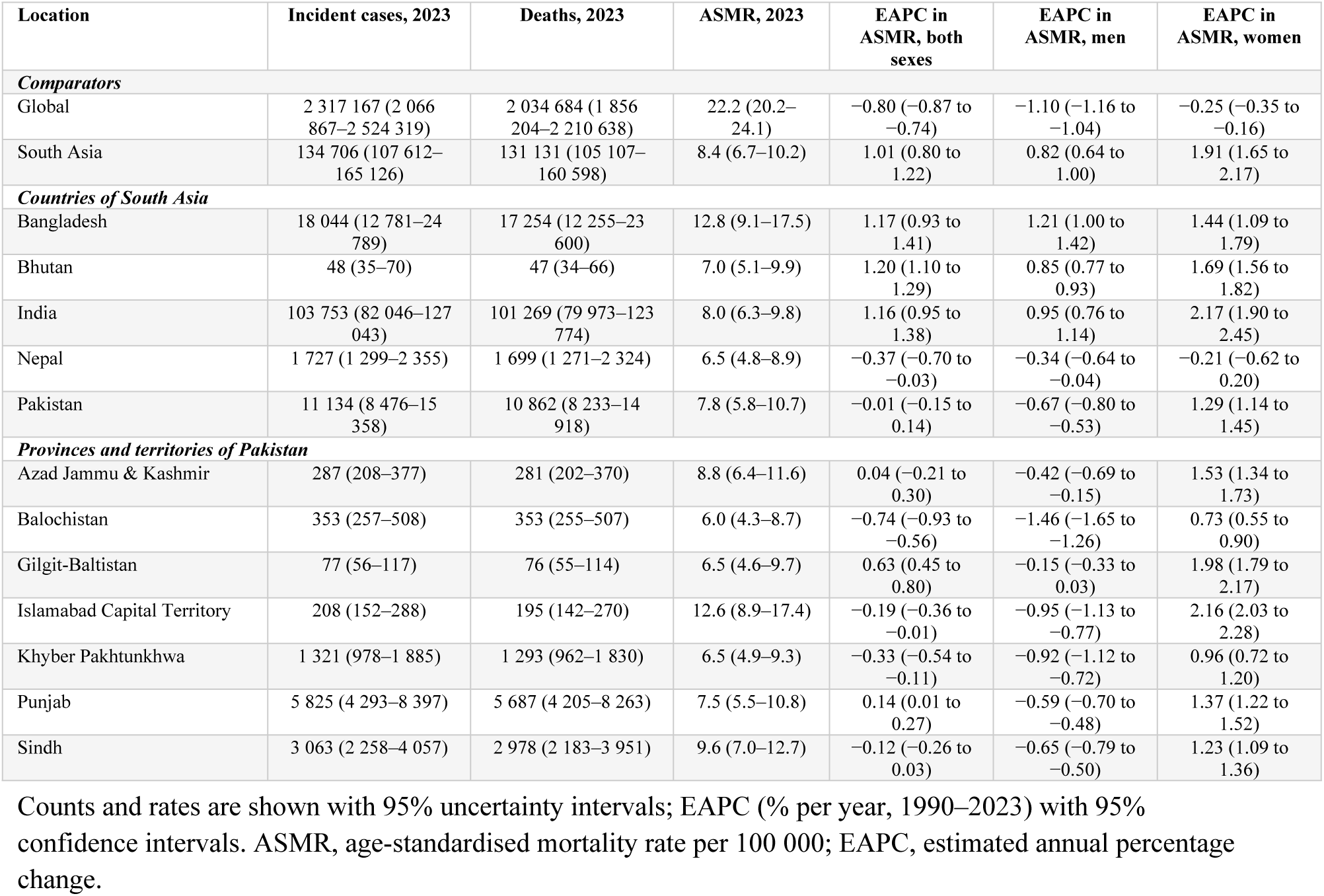
Lung cancer incidence, deaths and trends in age-standardised mortality by location and sex.

### Trends from 1990 to 2023

Lung cancer deaths in Pakistan rose by 178.2% between 1990 and 2023, from 3,904 (2,736–5,368) to 10,862. Of the 6,959 additional deaths, 85.2% were attributable to population growth, 2.6% to population ageing and 12.2% to changes in age-specific death rates. Age-standardised rates showed no overall trend: the EAPC was 0.10 (95% CI −0.04 to 0.25) for the ASIR and −0.01 (−0.15 to 0.14) for the ASMR. This average concealed a non-linear pattern, in which the ASMR declined slowly from 7.1 in 1990 to 6.7 in 2019 and then rose to 7.8 in 2023; the log-linear model therefore fitted poorly (R² < 0.01). In contrast, age-standardised incidence rose in South Asia (EAPC 1.05; 0.83 to 1.27), India (1.18; 0.96 to 1.41) and Bangladesh (1.18; 0.92 to 1.44), and fell globally (−0.56; −0.63 to −0.49). Across provinces and territories, the ASMR rose slightly in Punjab (0.14; 0.01 to 0.27) and Gilgit-Baltistan (0.63; 0.45 to 0.80), fell in Balochistan (−0.74; −0.93 to −0.56), Khyber Pakhtunkhwa (−0.33; −0.54 to −0.11) and Islamabad Capital Territory (−0.19; −0.36 to −0.01), and was stable in Azad Jammu and Kashmir and Sindh (Fig 1). Several both-sex models in Pakistan and its provinces had R² below 0.5, reflecting flat or non-linear trends (S1 Appendix).

**Fig 1.**
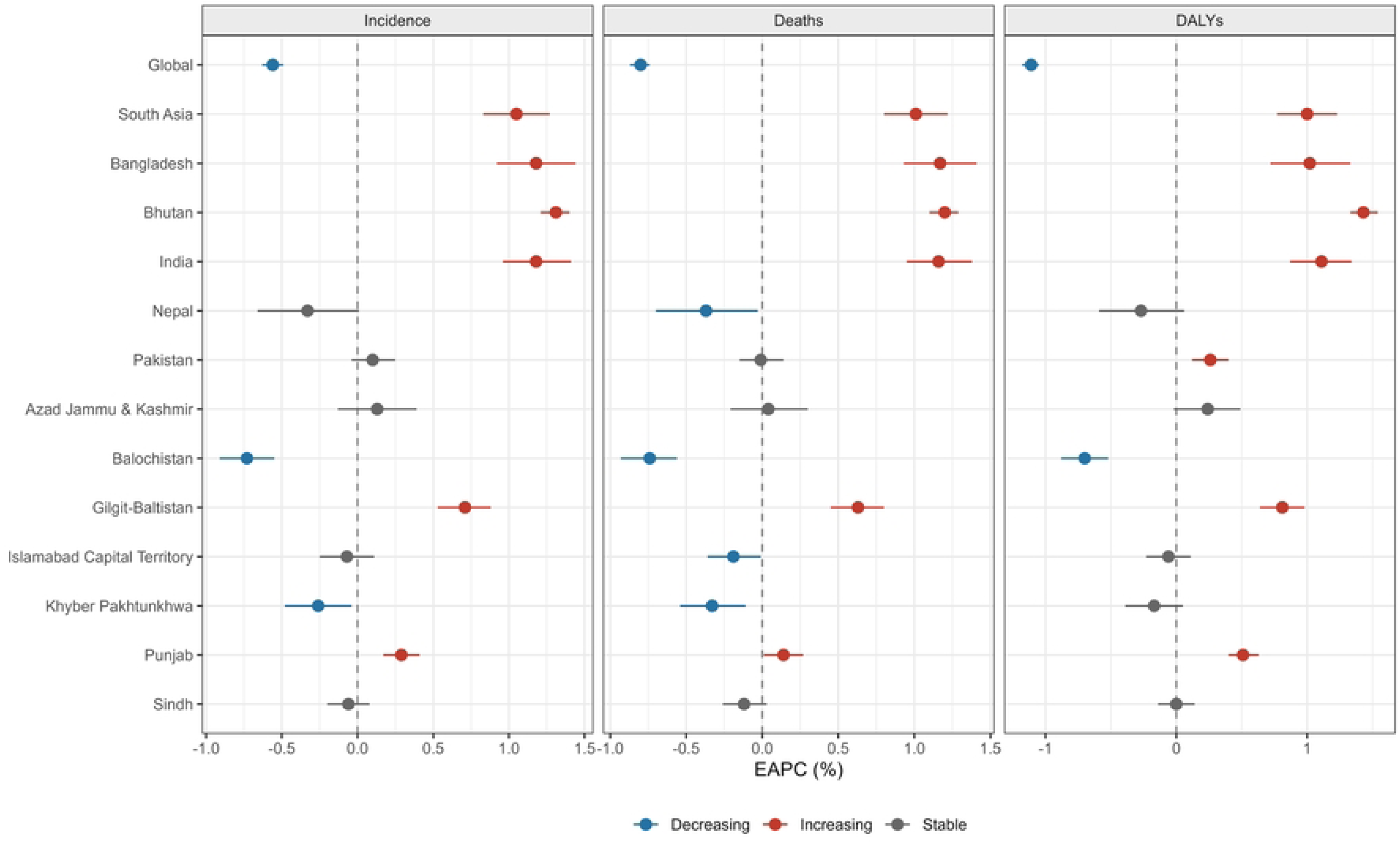
Estimated annual percentage change in age-standardised lung cancer rates, 1990– 2023. Estimated annual percentage change (EAPC) in age-standardised incidence, mortality and DALY rates by location, from log-linear regression. Points show the EAPC and bars the 95% confidence interval; trends are classified as increasing, decreasing or stable. DALY, disability-adjusted life year.

### Differences by sex

The stable national trend concealed opposite trends in men and women. In Pakistan, the ASMR fell in men (EAPC −0.67; 95% CI −0.80 to −0.53) but rose in women (1.29; 1.14 to 1.45) (Fig 2). The female ASMR rose in all seven provinces and territories, fastest in Islamabad Capital Territory (2.16; 2.03 to 2.28) and Gilgit-Baltistan (1.98; 1.79 to 2.17), whereas the male ASMR fell or was stable. As a result, the ASMR in 2023 was similar in men (8.1; 95% UI 5.3–13.3) and women (7.4; 5.1–10.8), a male-to-female ratio of 1.10, compared with 2.38 in India and 2.36 globally. In Punjab, women had a slightly higher ASMR than men (ratio 0.95).

**Fig 2.**
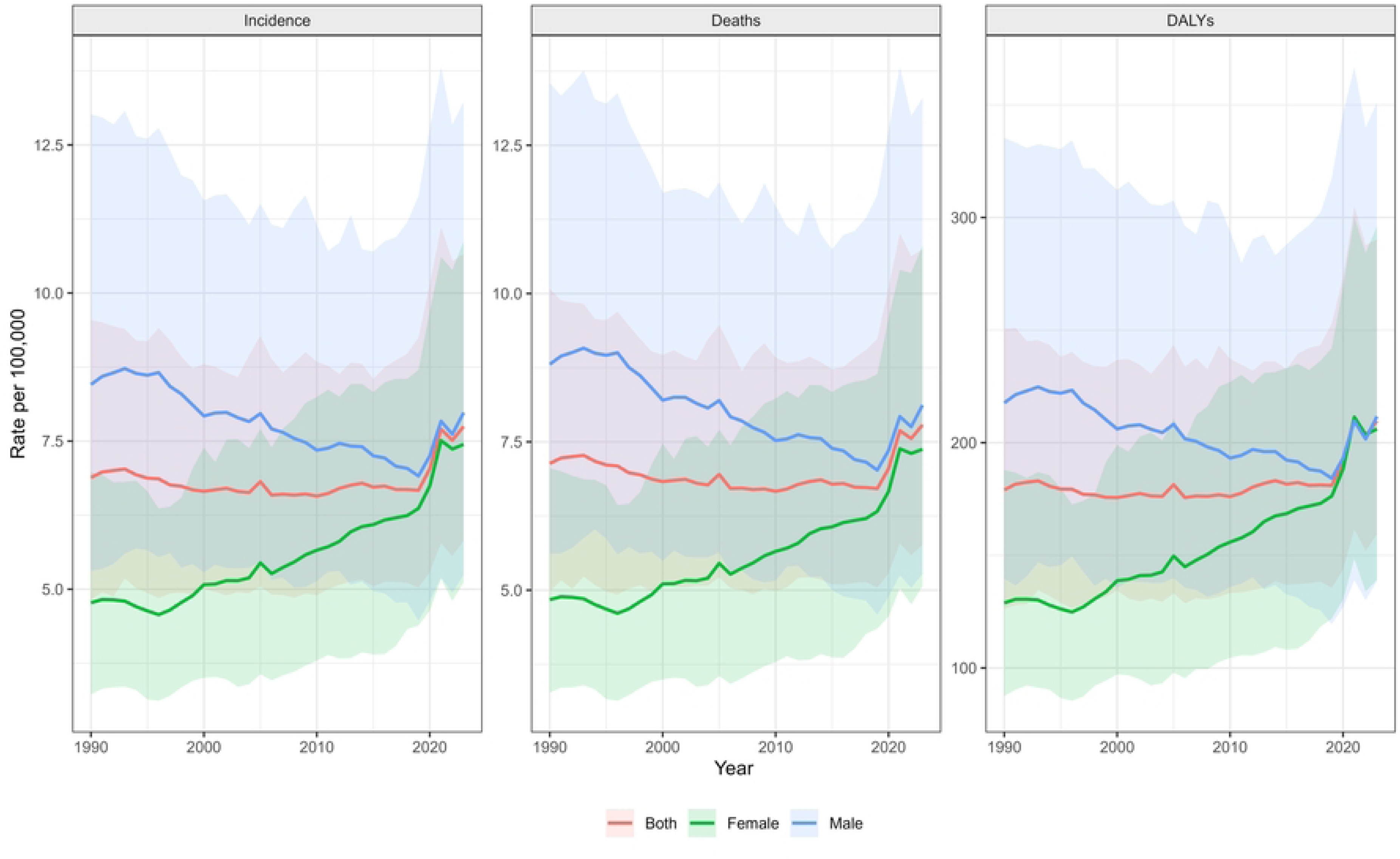
Age-standardised lung cancer rates in Pakistan by sex, 1990–2023. Age-standardised incidence, mortality and disability-adjusted life year (DALY) rates per 100,000 for both sexes, females and males. Shaded bands show 95% uncertainty intervals.

### Attributable risk factors

In Pakistan in 2023, smoking was the leading risk factor for lung cancer death, with a PAF of 41.3% (31.0%–52.3%), equal to 4,491 (2,859–6,910) deaths, down from 57.6% (47.2%–67.8%) in 1990 (Table 2; Fig 3). Household air pollution accounted for 19.3% (12.9%–26.7%), down from 30.0% (20.7%–41.0%), and ambient particulate matter for 15.6% (10.4%–21.4%), up from 9.9% (5.3%–16.7%). Secondhand smoke (11.4%; 9.1%–13.8%) and occupational carcinogens (7.8%; 5.2%–10.6%) contributed smaller shares.

**Fig 3.**
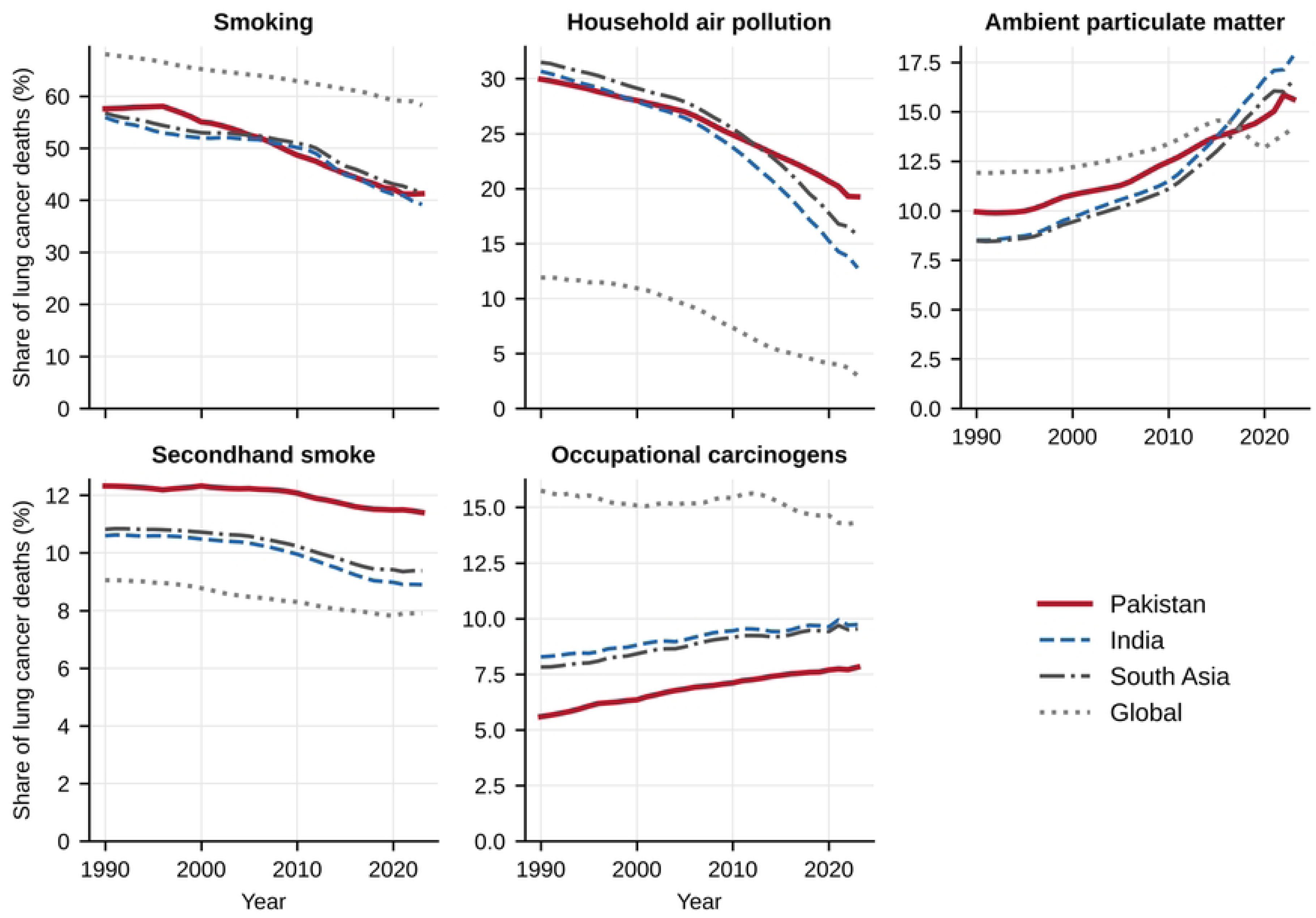
Share of lung cancer deaths attributable to five risk factors, 1990–2023. Population attributable fraction (%) of lung cancer deaths, both sexes, for Pakistan, India, South Asia and the world. Fractions for different risk factors overlap and should not be summed. Values for each province and territory are given in Table 2.

**Table 2.**
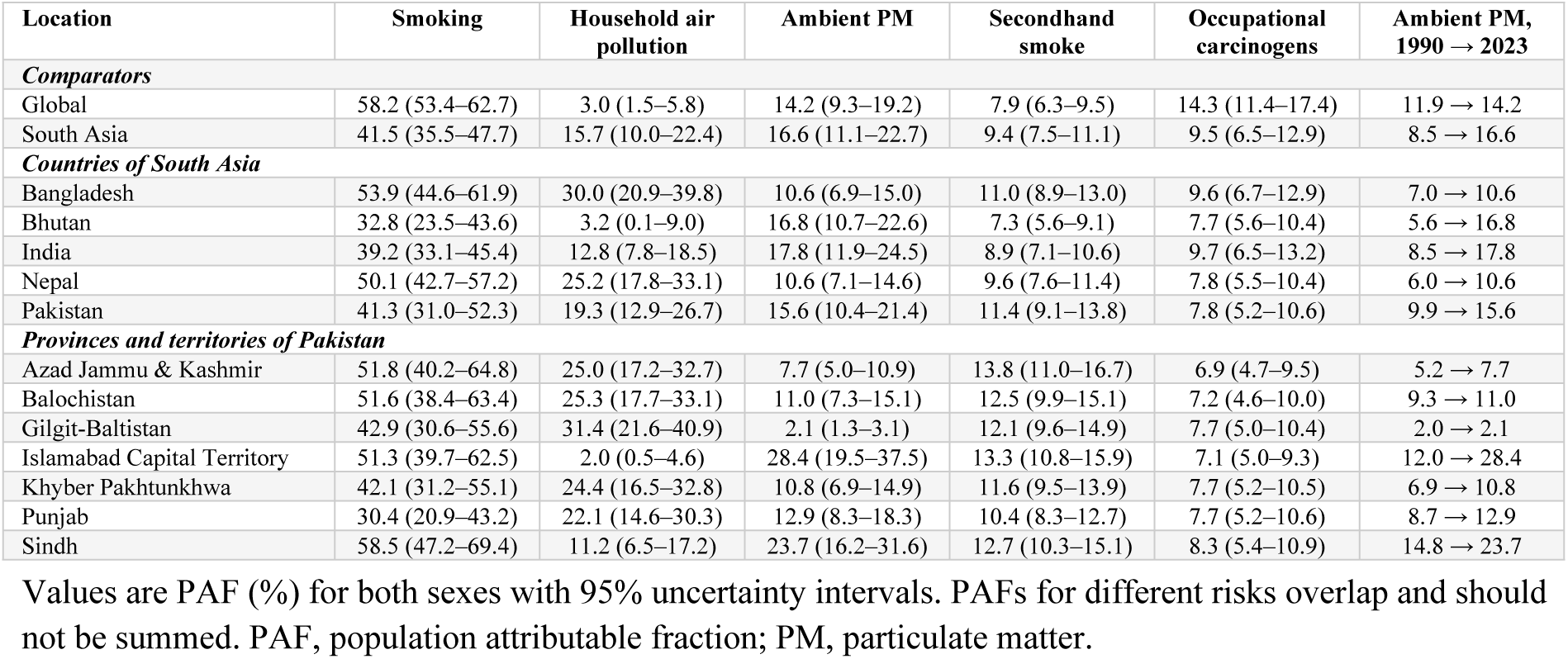
Population attributable fraction (%) of lung cancer deaths by risk factor and location, 2023.

| **Location** | **Smoking** | **Household air pollution** | **Ambient PM** | **Secondhand smoke** | **Occupational carcinogens** | **Ambient PM, 1990 → 2023** |
|---|---|---|---|---|---|---|
| ***Comparators*** |  |  |  |  |  |  |
| Global | 58.2 (53.4–62.7) | 3.0 (1.5–5.8) | 14.2 (9.3–19.2) | 7.9 (6.3–9.5) | 14.3 (11.4–17.4) | 11.9 → 14.2 |
| South Asia | 41.5 (35.5–47.7) | 15.7 (10.0–22.4) | 16.6 (11.1–22.7) | 9.4 (7.5–11.1) | 9.5 (6.5–12.9) | 8.5 → 16.6 |
| ***Countries of South Asia*** |  |  |  |  |  |  |
| Bangladesh | 53.9 (44.6–61.9) | 30.0 (20.9–39.8) | 10.6 (6.9–15.0) | 11.0 (8.9–13.0) | 9.6 (6.7–12.9) | 7.0 → 10.6 |
| Bhutan | 32.8 (23.5–43.6) | 3.2 (0.1–9.0) | 16.8 (10.7–22.6) | 7.3 (5.6–9.1) | 7.7 (5.6–10.4) | 5.6 → 16.8 |
| India | 39.2 (33.1–45.4) | 12.8 (7.8–18.5) | 17.8 (11.9–24.5) | 8.9 (7.1–10.6) | 9.7 (6.5–13.2) | 8.5 → 17.8 |
| Nepal | 50.1 (42.7–57.2) | 25.2 (17.8–33.1) | 10.6 (7.1–14.6) | 9.6 (7.6–11.4) | 7.8 (5.5–10.4) | 6.0 → 10.6 |
| Pakistan | 41.3 (31.0–52.3) | 19.3 (12.9–26.7) | 15.6 (10.4–21.4) | 11.4 (9.1–13.8) | 7.8 (5.2–10.6) | 9.9 → 15.6 |
| ***Provinces and territories of Pakistan*** |  |  |  |  |  |  |
| Azad Jammu & Kashmir | 51.8 (40.2–64.8) | 25.0 (17.2–32.7) | 7.7 (5.0–10.9) | 13.8 (11.0–16.7) | 6.9 (4.7–9.5) | 5.2 → 7.7 |
| Balochistan | 51.6 (38.4–63.4) | 25.3 (17.7–33.1) | 11.0 (7.3–15.1) | 12.5 (9.9–15.1) | 7.2 (4.6–10.0) | 9.3 → 11.0 |
| Gilgit-Baltistan | 42.9 (30.6–55.6) | 31.4 (21.6–40.9) | 2.1 (1.3–3.1) | 12.1 (9.6–14.9) | 7.7 (5.0–10.4) | 2.0 → 2.1 |
| Islamabad Capital Territory | 51.3 (39.7–62.5) | 2.0 (0.5–4.6) | 28.4 (19.5–37.5) | 13.3 (10.8–15.9) | 7.1 (5.0–9.3) | 12.0 → 28.4 |
| Khyber Pakhtunkhwa | 42.1 (31.2–55.1) | 24.4 (16.5–32.8) | 10.8 (6.9–14.9) | 11.6 (9.5–13.9) | 7.7 (5.2–10.5) | 6.9 → 10.8 |
| Punjab | 30.4 (20.9–43.2) | 22.1 (14.6–30.3) | 12.9 (8.3–18.3) | 10.4 (8.3–12.7) | 7.7 (5.2–10.6) | 8.7 → 12.9 |
| Sindh | 58.5 (47.2–69.4) | 11.2 (6.5–17.2) | 23.7 (16.2–31.6) | 12.7 (10.3–15.1) | 8.3 (5.4–10.9) | 14.8 → 23.7 |

Values are PAF (%) for both sexes with 95% uncertainty intervals. PAFs for different risks overlap and should not be summed. PAF, population attributable fraction; PM, particulate matter.

The risk profile differed sharply by sex (Table 3). Among men, smoking accounted for 63.1% (55.1%–70.0%) of lung cancer deaths, followed by ambient particulate matter (17.4%; 11.6%–24.1%) and household air pollution (17.0%; 10.8%–24.3%). Among women, household air pollution was the leading risk (21.9%; 14.5%–30.1%), followed by smoking (15.2%; 7.2%–27.5%), ambient particulate matter (13.5%; 9.0%–18.4%) and secondhand smoke (12.9%; 10.5%–15.3%). Between 1990 and 2023, the age-standardised death rate attributable to ambient particulate matter in Pakistani women rose by 3.14% per year (95% CI 2.90 to 3.38) and that attributable to occupational carcinogens by 5.78% per year (5.43 to 6.13), whereas the smoking-attributable rate in men fell by 1.17% per year (−1.29 to −1.04).

**Table 3.**
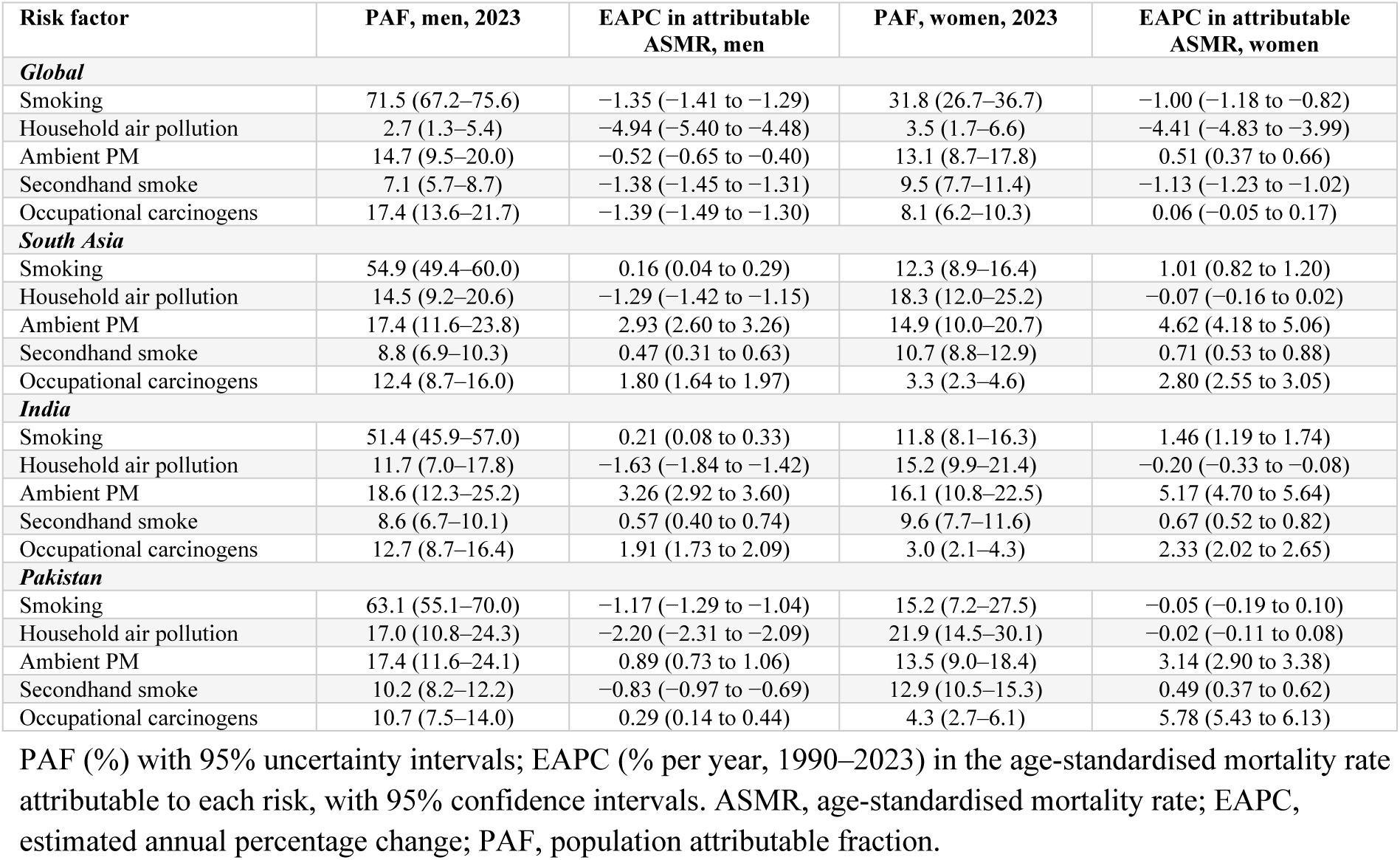
Attributable fraction of lung cancer deaths in 2023 and trends in attributable mortality by sex.

Within Pakistan, the ambient particulate matter share rose in every province and territory between 1990 and 2023, although only marginally in Gilgit-Baltistan (2.0% to 2.1%). The largest increases were in Islamabad Capital Territory, from 12.0% to 28.4% (19.5%–37.5%), and Sindh, from 14.8% to 23.7% (16.2%–31.6%). Household air pollution remained a larger share than ambient particulate matter in five of the seven provinces and territories (all except Islamabad Capital Territory and Sindh), and was highest in Gilgit-Baltistan (31.4%; 21.6%– 40.9%) and Balochistan (25.3%; 17.7%–33.1%) and lowest in Islamabad Capital Territory (2.0%; 0.5%–4.6%) (Table 2).

## Discussion

This study provides a comprehensive assessment of the lung cancer burden attributable to tobacco and air pollution in Pakistan, its provinces and territories, and South Asia from 1990 to 2023, using GBD 2023 estimates. Lung cancer deaths in Pakistan rose by 178.2% to 10,862 in 2023, while the national ASMR of 7.8 per 100,000 was much lower than the global estimate of 22.2 but comparable to South Asia (8.4) and India (8.0) [1, 16]. The main findings were a rise in mortality among women in every province and territory, a narrowing of the gap between men and women that is far more marked than elsewhere in the region, and a shift in attributable risk from smoking and household air pollution towards ambient particulate matter.

Despite the large increase in deaths, the national ASMR showed no overall linear trend. The decomposition showed that population growth accounted for 85.2% of the additional deaths, ageing for 2.6% and changes in age-specific rates for 12.2%. Similar patterns have been reported in global cancer analyses, in which absolute deaths rise with population growth and demographic transition even when age-standardised rates are stable or falling [16]. The national ASMR, however, declined until 2019 and rose afterwards, so the near-zero EAPC should not be read as evidence of an unchanging risk. Improvements in age-specific rates will not reduce the total number of deaths unless accompanied by effective population-level prevention and cancer control.

Although Pakistan and India had similar ASMRs, their trends differed: South Asia, India and Bangladesh showed rising age-standardised incidence and mortality, whereas Pakistan’s national rates were comparatively stable. These differences may reflect variation in tobacco use, environmental exposure, population characteristics, cancer registration and access to health care; global statistics show large geographical variation in lung cancer incidence and mortality owing to unequal distribution of risk factors and of cancer prevention and care [1]. Pakistan’s stable national trend should therefore not be interpreted as an unchanged environmental risk profile, particularly given the increasing contribution of ambient particulate matter.

One of the most important findings was the divergence in mortality trends between men and women in Pakistan. The ASMR declined among men (EAPC −0.67) and increased among women (1.29), and the same pattern was seen in all seven provinces and territories, with the fastest increases in women in Islamabad Capital Territory (2.16) and Gilgit-Baltistan (1.98).

The gap between the sexes therefore narrowed, with an ASMR of 8.1 in men and 7.4 in women in 2023; the male-to-female ratio of 1.10 was much lower than in India (2.38) and globally (2.36). The usual male predominance in lung cancer mortality thus appears much less pronounced in Pakistan than in other populations.

Tobacco smoking has long been considered the predominant determinant of lung cancer, particularly among men, with its causal role established by decades of epidemiological research [19–21]. Tobacco use in Pakistan is far more prevalent in men than in women [22], and a Pakistani case–control study identified smoking as an important determinant of lung cancer [23]. The rising mortality among women, however, suggests that tobacco use alone cannot explain the changing sex-specific pattern. Other exposures, including household air pollution, ambient particulate matter and secondhand smoke, may contribute, and differences in smoking history, exposure duration, biological susceptibility, histological type and diagnostic patterns may also influence sex-specific trends. Our ecological findings cannot establish which individual exposures explain the increase among Pakistani women.

Smoking remained the leading attributable risk in 2023, accounting for 41.3% of deaths (about 4,491), although its PAF fell from 57.6% in 1990. This decline may reflect changes in tobacco exposure and other population-level determinants, but the present analysis cannot establish the mechanisms. Smoking is an established cause of lung cancer [22, 24], and its continued contribution in Pakistan makes tobacco control a priority, including taxation, advertising restrictions, smoke-free public places, cessation services and public awareness programmes [20, 22].

Household air pollution accounted for 19.3% of lung cancer deaths in Pakistan in 2023. Although its PAF fell from 30.0% in 1990, it remained a major risk, particularly for women (21.9%, compared with 17.0% in men), and was the leading attributable risk among women, ahead of smoking (15.2%), whereas smoking accounted for 63.1% of deaths in men.

Combustion of wood, coal, animal dung and crop residues produces particulate matter and other potentially carcinogenic compounds, and exposure is prolonged for people who spend long periods in poorly ventilated cooking areas. A meta-analysis has shown an association between household coal use and lung cancer [25], and the World Health Organization recognises household air pollution as a risk factor for non-communicable diseases, including lung cancer [26]. Women’s greater exposure to cooking smoke is a plausible explanation for their higher PAF, and prevention for women should extend beyond tobacco control to cleaner cooking fuels and better household ventilation.

In contrast to smoking and household air pollution, whose shares fell, the share of lung cancer deaths attributable to ambient particulate matter rose from 9.9% in 1990 to 15.6% in 2023. Fine particles (PM2.5) penetrate deep into the respiratory tract and can cause chronic inflammation, oxidative stress and carcinogenesis, and outdoor air pollution and particulate matter are classified as Group 1 carcinogens [3]. A meta-analysis confirmed the association between outdoor particulate matter and lung cancer [27], and recent GBD analyses have identified ambient particulate matter as an important and geographically variable contributor to lung cancer mortality [28, 29]. The ambient particulate matter share rose in every province and territory, most in Islamabad Capital Territory (12.0% to 28.4%) and Sindh (14.8% to 23.7%), indicating that outdoor air pollution is becoming a major cause of lung cancer death in some of the most urbanised areas of Pakistan. Urbanisation, industrial emissions, road traffic, construction and combustion all contribute to particulate exposure, and the World Bank has documented a substantial health burden from ambient and household air pollution in Pakistan [30]; this analysis, however, did not measure the contribution of individual pollution sources.

Household air pollution remained a larger contributor than ambient particulate matter in five of the seven provinces and territories, with the highest shares in Gilgit-Baltistan (31.4%) and Balochistan (25.3%) and the lowest in Islamabad Capital Territory (2.0%), which may reflect differences in household fuel use, socioeconomic conditions and access to clean energy [25, 26]. Secondhand smoke and occupational carcinogens accounted for 11.4% and 7.8% of deaths. Secondhand smoke exposes non-smokers to carcinogens [24]; diesel engine exhaust is a Group 1 carcinogen [31], and a Pakistani case–control study reported associations with diesel exhaust, pesticides, welding fumes and wood dust [23]. The occupational PAF was higher in men (10.7%) than in women (4.3%), but the attributable rate in women rose by 5.78% per year; a large relative increase from a low base does not necessarily indicate a large absolute burden, but it suggests that occupational exposures among women deserve attention.

The ASMR was highest in Islamabad Capital Territory (12.6 per 100,000) and Sindh (9.6) and lowest in Balochistan (6.0), whereas Punjab had the largest number of deaths (5,687). Counts and age-standardised rates therefore capture different aspects of the burden. Differences in population size, environmental exposure, access to health care and diagnostic capacity may contribute to provincial variation, and existing registry data from Pakistan highlight the need for stronger population-based cancer surveillance [32].

These results have several public health implications. First, smoking remains the largest attributable contributor, particularly among men, and tobacco-control policies should continue to be strengthened. Second, the growing contribution of ambient particulate matter calls for better air-quality policies, including lower industrial emissions, cleaner transport and fuel and continuous monitoring. Third, household air pollution remains important, especially for women and in Gilgit-Baltistan and Balochistan, so access to clean cooking and household energy should be improved. Fourth, the rising mortality among women suggests that lung cancer prevention should address environmental and occupational exposures as well as tobacco. Better cancer registration, diagnosis and timely treatment will also be needed, and a large proportion of cancer deaths could be avoided by interventions on modifiable risk factors and stronger cancer-control infrastructure [1, 16, 33].

### Strengths and limitations

This study used the most recent GBD estimates to assess lung cancer across Pakistan’s seven provinces and territories and South Asia over 34 years, combining age-standardised rates, EAPCs, sex-specific analyses, decomposition and PAFs for five risk factors within one standardised framework, reported according to GATHER [15]. It also has limitations. First, it relies on modelled GBD estimates rather than individual-level data, so the findings depend on the availability and quality of the underlying data and models; this is particularly relevant where cancer registration and cause-of-death certification are incomplete, and province-specific exposure data for smoking and air pollution in Pakistan are limited, so provincial attributable estimates may partly reflect modelled or national inputs. Second, the ecological design cannot establish individual causal relationships. Third, PAFs are counterfactual estimates rather than observed proportions of deaths, and PAFs for different risks overlap and cannot be summed. Fourth, the analysis cannot account for individual variation in exposure level and duration, smoking history or multiple exposures. Fifth, a single EAPC described several trends poorly, notably the national ASMR, which fell until 2019 and then rose.

Finally, no data were available on histological type, stage, treatment or survival, and uncertainty may vary across provinces because of differences in data availability. These limitations are common to modelled global health estimates [15, 34].

## Conclusions

The number of lung cancer deaths in Pakistan has nearly tripled since 1990, mainly because of population growth. Smoking remains the largest attributable risk, but mortality is rising among women in every province and territory, household air pollution outweighs smoking among women, and the contribution of ambient particulate matter is increasing, especially in Islamabad Capital Territory and Sindh. Stronger tobacco control, reduction of ambient air pollution, cleaner household energy and better cancer surveillance should be pursued as complementary strategies, targeted by province and sex. Future work with individual-level exposure data, population-based registries and clinical outcomes is needed to clarify the mechanisms.

## Data Availability

All data used in this study are publicly available from the Institute for Health Metrics and Evaluation (IHME) Global Burden of Disease Study 2023 Results Tool: https://vizhub.healthdata.org/gbd-results/. The data were accessed on 3 November 2026. No primary data were collected or generated for this study.

## Acknowledgments

We thank the Institute for Health Metrics and Evaluation and the Global Burden of Disease collaborators for making the GBD 2023 estimates publicly available.

## Supporting information

**S1 Appendix. Supplementary tables.** Table S1, incidence, deaths and DALYs in 2023 (counts and age-standardised rates with 95% uncertainty intervals); Table S2, EAPC with 95% CI and R² for every location, measure and sex; Table S3, population attributable fractions for each risk factor, location and sex, 1990 and 2023; Table S4, EAPC in attributable age-standardised mortality rates; Table S5, decomposition of the change in cases and deaths in Pakistan.

